# Knowledge, preparedness and educational needs regarding cannabis-based medicine among healthcare professionals and health professions students in Zimbabwe: a cross-sectional survey

**DOI:** 10.64898/2026.12.01.26369420

**Authors:** Sangeeta Nathoo, Takudzwa Marimbita, Azhnee Noach, Gwendoline Kandawasvika, Charles C. Maponga

**Affiliations:** Department of Pharmacy and Pharmaceutical Sciences, Faculty of Medicine and Health Sciences, University of Zimbabwe, Harare, Zimbabwe; Independent researcher, Harare, Zimbabwe; Department of Child, Adolescent and Women’s Health, Faculty of Medicine and Health Sciences, University of Zimbabwe, Harare, Zimbabwe

**Author notes:** Corresponding author: (SN).

## Abstract

Zimbabwe legalised cannabis production for medicinal and scientific use in 2018 and later allowed hemp-derived cannabidiol products to be registered as complementary medicines, but healthcare professionals’ preparedness to advise patients on these products has not been studied. We assessed knowledge, attitudes, preparedness and educational needs regarding cannabis-based medicine among healthcare professionals and health professions students in Zimbabwe. A cross-sectional survey was conducted between October 2025 and September 2026 using electronic and paper questionnaires distributed through professional networks, clinics, conferences and continuing education events. After exclusion of records without consent and duplicate submissions, 327 participants were analysed: pharmacists (38.6%), students (24.4%), physicians (17.3%), nurses (14.5%) and wellness therapists (5.2%). Most agreed that cannabis can be useful as medicine (86.5%), but only 57.8% felt prepared to counsel patients and 15.4% had received training on cannabis-based medicine. The median knowledge score was 5 of 8 (interquartile range 3–7), and on seven of the eight knowledge statements “unsure” was more common than an incorrect answer. Knowledge differed by profession (median 6 among pharmacists and 4 among physicians and nurses; p < 0.001). After adjustment, each additional correct answer was associated with higher odds of feeling prepared (odds ratio 1.37, 95% confidence interval 1.21–1.54), whereas differences by profession were not statistically significant. More than half of respondents were unsure about childhood seizure disorders and multiple sclerosis spasticity, two indications supported by authorised cannabinoid medicines. Respondents relied mainly on the internet or social media for information (73.7%), yet 94.0% preferred continuing professional education. Support for cannabis-based medicine in Zimbabwe exceeds professional preparedness, and knowledge gaps reflect uncertainty more than misconception. Curricula and continuing professional development should address evidence-based indications, cannabinoid pharmacology, drug interactions, safety including pregnancy, and the national regulatory framework.

## Introduction

Cannabis-based medicines (CBMs) have moved from the margins of pharmacotherapy into regulated clinical use in many countries. Purified cannabidiol (CBD), synthetic tetrahydrocannabinol (THC) analogues and standardised botanical extracts now have authorised uses, while a much larger market of CBD products is sold with variable quality and limited evidence [1–3]. Safe use of these products depends on healthcare professionals who can distinguish evidence-based indications from popular claims, recognise drug interactions and vulnerable patients, and explain the legal position to patients.

Zimbabwe was among the first African countries to legalise cannabis production for medicinal and scientific purposes, through Statutory Instrument 62 of 2018 [4]. In 2022, the Medicines Control Authority of Zimbabwe (MCAZ) invited applications to register hemp-derived CBD products as complementary medicines [5]. As in several other African countries, regulatory developments have largely prioritised cultivation and export, while clinical guidance and healthcare professional education have received comparatively less attention [6]. Patients in Zimbabwe already use cannabis for medical purposes [7], so healthcare professionals are likely to be asked about these products.

International studies consistently show that health professionals support medicinal cannabis more than they feel able to advise on it. Systematic reviews report broad support alongside poor self-perceived knowledge, little formal training and strong demand for education [8, 9]. The same pattern has been described among physicians [10–13], nurse practitioners [14], pharmacists [15, 16] and students [17, 18], and objective knowledge remains limited even as patient use increases [19, 20]. Canadian physicians identified dosing and treatment planning as their largest knowledge gaps [10], and German medical students reported limited confidence in managing cannabis therapy and expressed a need for further training [21]. An expert consensus has since defined six core competencies for medical cannabis education: the endocannabinoid system, the constituents of the cannabis plant and their effects, the legal and regulatory framework, the evidence base for commonly treated conditions, the risks of use, and basic clinical management [22]. Most published research on this subject has been conducted in North America, Europe and Australia. African data are scarce: a qualitative study of Ghanaian clinicians found that stigma and uncertainty about the law shaped prescribing intentions [23], and African pharmacists have been described as needing specific preparation for a role in cannabinoid care [24]. To date, no published studies have examined Zimbabwean healthcare professionals’ knowledge of, or attitudes towards, CBM.

Educational planning needs local evidence on what professionals know, where uncertainty is concentrated, which groups are least prepared, and how they would prefer to learn. Data from students as well as practising professionals are particularly useful for curriculum design and continuing professional development. This study therefore aimed to describe knowledge, attitudes, preparedness, perceived barriers, perceived medical uses and educational needs regarding CBM among healthcare professionals and health professions students in Zimbabwe. It also aimed to compare these across professional groups and to explore characteristics associated with self-reported preparedness to counsel patients.

## Materials and methods

### Study design

A cross-sectional survey was conducted as part of a larger study of the acceptability of CBM in Zimbabwe, which also included a survey of patients and caregivers and the development of a compounded topical preparation; those components are reported separately. The study is reported in accordance with the STROBE statement for cross-sectional studies [25] and, for the electronic survey, the CHERRIES checklist [26] (S1 Checklist).

### Ethics statement

The study was approved by the Joint Research Ethics Committee for the University of Zimbabwe Faculty of Medicine and Health Sciences and Parirenyatwa Group of Hospitals (JREC/452/24; approved 17 October 2024 and renewed annually through 15 October 2027) and by the Medical Research Council of Zimbabwe (MRCZ/B/2863; approved 2 April 2025 and extended through 31 December 2026). The study was conducted in accordance with the Declaration of Helsinki. All participants gave informed consent before taking part: electronic participants indicated consent on the first page of the REDCap survey before they could proceed, and paper participants indicated consent by ticking the consent box on the questionnaire before answering. Participants were recruited between 22 October 2025 and 1 September 2026.

### Setting and participants

The survey was open to healthcare professionals practising in Zimbabwe, from any discipline, and to students enrolled in health professions programmes, in line with the study objective of assessing doctors, pharmacists, nurses, other healthcare professionals and health professions students. Recruitment initially focused on practising physicians, pharmacists and nurses; because their recruitment was slower than expected, distribution was extended to other disciplines and to students, who represent the future workforce whose training this study aimed to inform. Profession and student status were recorded so that groups could be compared.

### Sample size and recruitment

A target of 423 participants was calculated with the formula for a single proportion (expected proportion 0.50, 95% confidence, 5% margin of error, giving 385) plus 10% for incomplete responses. Recruitment used non-probability convenience sampling. The survey link and paper copies were distributed through email databases, clinics and hospitals, professional networks and associations, conferences and continuing medical education (CME) events.

These included the Zimbabwe Medical Association (ZiMA) Annual Scientific Conference (Masvingo, 26–30 August 2026) and a Drug and Toxicology Information Service (DATIS) pharmacists’ CME meeting. Because recruitment was slower than expected, an optional prize draw for US$50 vouchers, funded by the first author, was introduced in August 2026. Entry was voluntary and not required to complete the survey; entries were kept separate from survey responses and were not included in the analytical dataset, and winners were drawn at random. Respondents could also choose to leave an email address to be contacted about future educational opportunities; these addresses were used to identify duplicate submissions and were removed from the analytical dataset. Electronic responses were time-stamped between 22 October 2025 and 1 September 2026. Because the number of people who received the invitation could not be established across recruitment routes, a response rate could not be calculated.

### Questionnaire

The questionnaire was developed for this study from published surveys of healthcare professionals’ knowledge of and attitudes towards medical cannabis [10–15], with items adapted to the Zimbabwean context. Drafts were reviewed by the research supervisors for relevance and clarity and piloted before use. The pilot version relied on self-rated knowledge; in the final version, this was replaced with factual statements, the instrument was shortened, and items were added for students. Pilot responses were not included in the analysis.

The final questionnaire had five sections: (1) demographic and professional characteristics, including previous CBM training, experience of prescribing, dispensing, recommending or administering CBM, and whether participants had patients using cannabis products; (2) eight knowledge statements on onset after inhalation, THC as the main intoxicating constituent, cannabinoid receptors, drug interactions, anti-inflammatory effects, routes of administration, use in pregnancy and the abuse potential of CBD; (3) seven attitude statements, including preparedness to counsel patients; (4) six perceived barriers and nine perceived medical uses; and (5) preferred dosage forms, acceptable monthly cost, current and preferred sources of information, and interest in future education. Knowledge, attitude, barrier and use items were rated on a five-point scale from “strongly agree” to “strongly disagree”, with a midpoint of “unsure”. Information-source and dosage-form items were answered yes or no. The questionnaire and consent form are provided as S1 File. The survey was administered in REDCap [27, 28]. Paper questionnaires were entered into REDCap by a research assistant, ticked off once entered and filed securely.

### Data cleaning

The REDCap export contained 352 records. Records in which consent was declined (n = 2) or not recorded (n = 10) were excluded. The remaining 340 records were screened for duplicate submissions. Pairs of records were treated as duplicates when they were identical across all answered items (three pairs, submitted minutes apart or both without a completion timestamp) or when they shared the same contact email address, profession, gender, and a consistent age (ten pairs). In each pair, the more complete record was retained; where completeness was equal, the later submission was retained unless it contained an implausible value. Following exclusion of 13 apparent duplicate records, 327 participants were included in the analysis.

### Scoring

Each knowledge statement was scored against a predefined answer key derived from the literature (Table 2). Agreement or strong agreement was scored as correct for true statements, and disagreement or strong disagreement was scored as correct for false statements; unsure and incorrect responses were scored as not correct. The CBD abuse statement was keyed as true in line with the World Health Organization’s conclusion that CBD shows no abuse or dependence potential [29]. A total knowledge score (0–8) was calculated for respondents who answered all eight items. For the educational needs assessment, factual knowledge and individual attitudes were analysed separately to identify specific gaps in knowledge and perceived preparedness. Attitude, barrier and perceived-use items were analysed individually and were not combined into composite scores. Preparedness to counsel, the outcome of the regression analysis, was measured with a single self-rated attitude item, “I am adequately prepared and willing to counsel on cannabis-based medicine”; respondents who agreed or strongly agreed were classified as prepared, and those who were unsure, disagreed, or strongly disagreed as not prepared. Internal consistency was assessed with the Kuder–Richardson formula 20 (KR-20) for the dichotomously scored knowledge items and Cronbach’s alpha for the seven attitude items.

### Statistical analysis

Categorical variables were reported as numbers and percentages of non-missing responses, and continuous variables as means (SD) or medians (IQR). Key proportions were given with 95% confidence intervals (CIs). Knowledge scores were compared across the five professional groups with the Kruskal–Wallis test, and categorical responses with the chi-square test, or Fisher’s exact test where expected cell counts were small. The same tests were used to compare responses by gender, student status, location (Harare or elsewhere) and highest qualification. These comparisons were exploratory and were not adjusted for multiple testing.

Factors associated with preparedness to counsel were examined by multivariable logistic regression, with knowledge score, profession (pharmacists as reference), previous CBM training, previous experience of prescribing, dispensing, recommending or administering CBM, age and gender as covariates, chosen a priori. Results are presented as odds ratios (ORs) with 95% CIs. As a sensitivity analysis, an ordinal logistic model was fitted to the full five-point preparedness response. Complete-case analysis was used for the regression models and available-case analysis elsewhere. All tests were two-sided with significance set at p < 0.05. Analyses were performed in Python 3.13 using pandas 3.0, SciPy 1.18 and statsmodels 0.15. The de-identified dataset and codebook are provided as S1 Dataset.

### Use of artificial intelligence

Generative AI tools assisted with language editing and statistical code development. The authors reviewed the code, analyses, and scientific interpretation and take responsibility for the manuscript and its accuracy.

## Results

### Participant characteristics

Of 352 records, 12 without consent and 13 duplicate submissions were excluded, leaving 327 participants (77.3% of the target sample). Characteristics are shown in Table 1. Pharmacists formed the largest group (38.6%), followed by students (24.4%), physicians (17.3%), nurses (14.5%) and wellness therapists (5.2%). The median age was 28 years (range 21–76), the median time in practice was 3 years, and 62.6% practised or studied in Harare. Only 15.4% (95% CI 11.9–19.8) had received any CBM training, 22.3% had ever prescribed, dispensed, recommended or administered a CBM, and 23.4% had patients currently using cannabis products. The 79 students had a median age of 22 years and 57.7% were women; of the 18 who named a discipline, 12 were studying pharmacy.

**Table 1.**
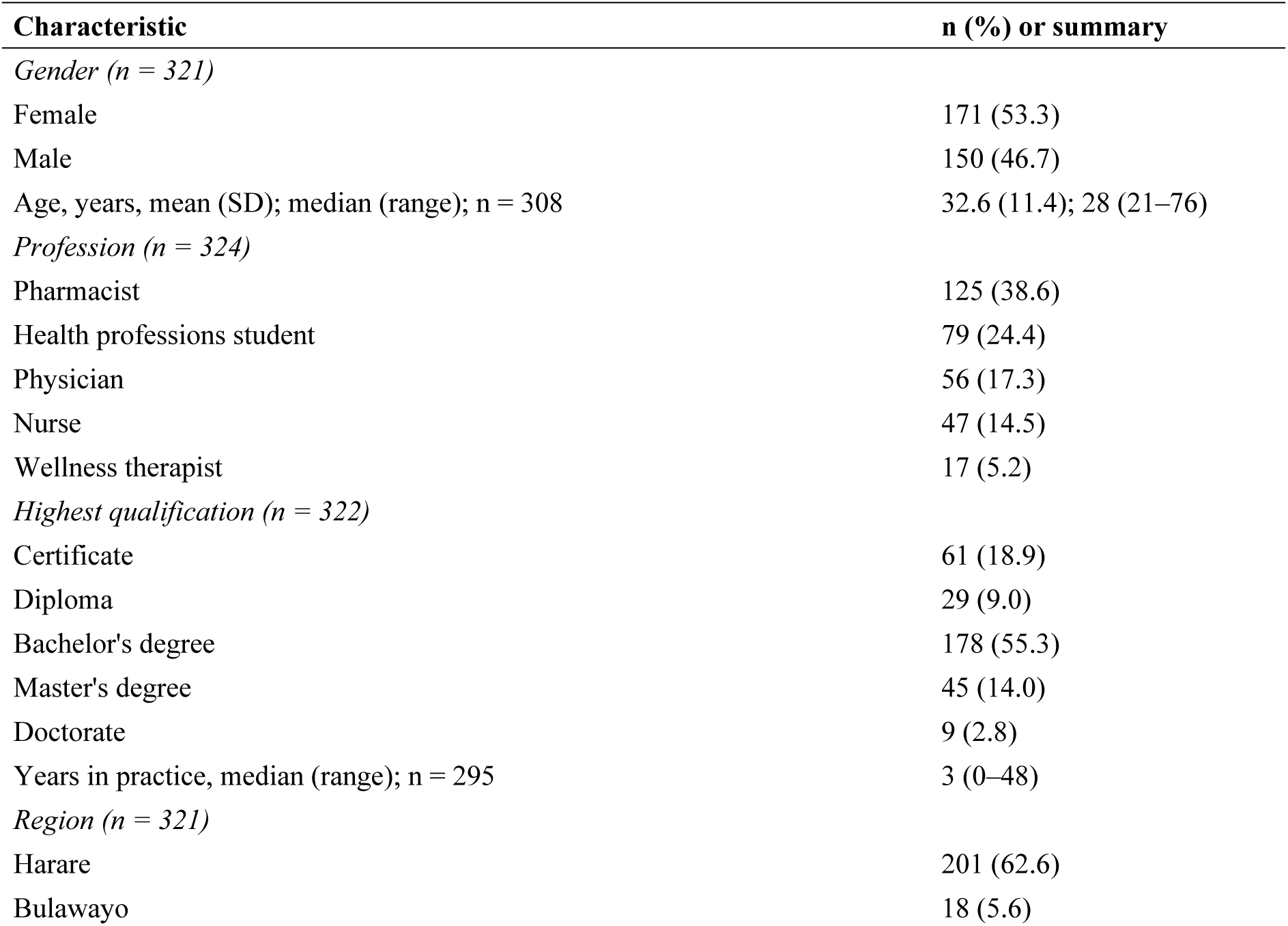
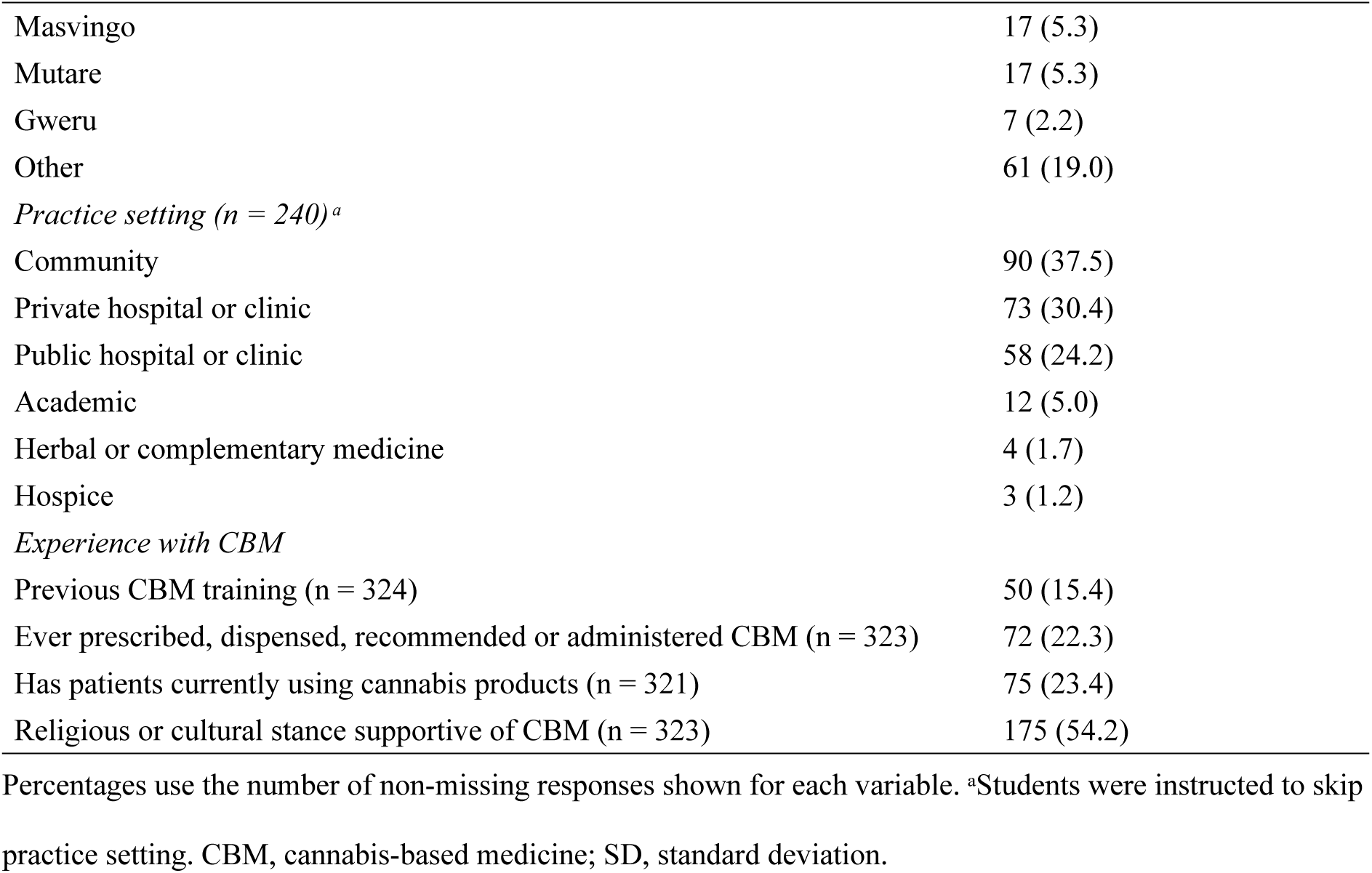
Characteristics of participants (N = 327)

| **Characteristic** | **n (%) or summary** |
|---|---|
| *Gender (n = 321)* |  |
| Female | 171 (53.3) |
| Male | 150 (46.7) |
| Age, years, mean (SD); median (range); n = 308 | 32.6 (11.4); 28 (21–76) |
| *Profession (n = 324)* |  |
| Pharmacist | 125 (38.6) |
| Health professions student | 79 (24.4) |
| Physician | 56 (17.3) |
| Nurse | 47 (14.5) |
| Wellness therapist | 17 (5.2) |
| *Highest qualification (n = 322)* |  |
| Certificate | 61 (18.9) |
| Diploma | 29 (9.0) |
| Bachelor's degree | 178 (55.3) |
| Master's degree | 45 (14.0) |
| Doctorate | 9 (2.8) |
| Years in practice, median (range); n = 295 | 3 (0–48) |
| *Region (n = 321)* |  |
| Harare | 201 (62.6) |
| Bulawayo | 18 (5.6) |
| Masvingo | 17 (5.3) |
| Mutare | 17 (5.3) |
| Gweru | 7 (2.2) |
| Other | 61 (19.0) |
| *Practice setting (n = 240)<sup>a</sup>* |  |
| Community | 90 (37.5) |
| Private hospital or clinic | 73 (30.4) |
| Public hospital or clinic | 58 (24.2) |
| Academic | 12 (5.0) |
| Herbal or complementary medicine | 4 (1.7) |
| Hospice | 3 (1.2) |
| *Experience with CBM* |  |
| Previous CBM training (n = 324) | 50 (15.4) |
| Ever prescribed, dispensed, recommended or administered CBM (n = 323) | 72 (22.3) |
| Has patients currently using cannabis products (n = 321) | 75 (23.4) |
| Religious or cultural stance supportive of CBM (n = 323) | 175 (54.2) |

Percentages use the number of non-missing responses shown for each variable. <sup>a</sup>Students were instructed to skip practice setting. CBM, cannabis-based medicine; SD, standard deviation.

### Knowledge

Responses to the knowledge statements are shown in Table 2. For seven of the eight statements, between 54.5% and 66.1% of respondents answered correctly. The exception was the statement that CBD has no abuse potential, with which only 38.2% agreed and 33.5% disagreed. On every other item, “unsure” was chosen more often than the incorrect answer: for example, 38.3% were unsure whether CBM is safe in pregnancy, whereas 7.2% considered it safe, and 26.8% were unsure about drug interactions, whereas 10.9% believed there were none. All eight items were answered by 316 respondents, whose median score was 5 (IQR 3–7; KR-20 = 0.79); 10.4% (33/316) answered all eight correctly, and 27.5% (87/316) answered three or fewer correctly.

**Table 2.** Responses to knowledge statements (%)

| **Statement (key)** | **n** | **SA** | **A** | **U** | **D** | **SD** | **Correct** |
|---|---|---|---|---|---|---|---|
| Inhaled preparations have a faster onset than oral preparations (T) | 322 | 18.0 | 48.1 | 25.5 | 5.0 | 3.4 | 66.1 |
| Cannabinoids act on cannabinoid receptors (T) | 319 | 12.9 | 51.7 | 32.3 | 2.2 | 0.9 | 64.6 |
| THC is the main intoxicating constituent of cannabis (T) | 323 | 33.4 | 30.7 | 29.1 | 3.1 | 3.7 | 64.1 |
| CBM does not interfere with other medicines (F) | 321 | 1.6 | 9.3 | 26.8 | 45.2 | 17.1 | 62.3 |
| Cannabinoids have anti-inflammatory effects (T) | 322 | 12.4 | 46.0 | 34.5 | 5.3 | 1.9 | 58.4 |
| Intravenous injection is a common route of administration (F) | 322 | 0.9 | 8.7 | 35.1 | 40.4 | 14.9 | 55.3 |
| CBM is safe during pregnancy (F) | 321 | 2.2 | 5.0 | 38.3 | 35.2 | 19.3 | 54.5 |
| CBD has no abuse potential (T) | 322 | 8.7 | 29.5 | 28.3 | 23.9 | 9.6 | 38.2 |

Values are percentages of non-missing responses; n is the number of respondents answering each statement. Percentages may not sum to 100 because of rounding. T, keyed true (agreement correct); F, keyed false (disagreement correct). SA, strongly agree; A, agree; U, unsure; D, disagree; SD, strongly disagree. CBD, cannabidiol; CBM, cannabis-based medicine; THC, delta-9-tetrahydrocannabinol.

### Attitudes and preparedness

Attitudes were favourable overall (Table 3; Cronbach’s alpha for the seven attitude items = 0.85, n = 313). Most respondents agreed that cannabis can be useful as medicine (86.5%, 95% CI 82.3–89.8) and that CBM education should be part of the professional curriculum (81.4%, 95% CI 76.8–85.3), and 72.6% supported legal medical use in Zimbabwe. Fewer would recommend CBM to a patient (66.5%) or considered it safe (65.0%), and only 57.8% (95% CI 52.3–63.1) felt adequately prepared and willing to counsel patients; 22.8% were unsure, and 19.4% disagreed.

**Table 3.**
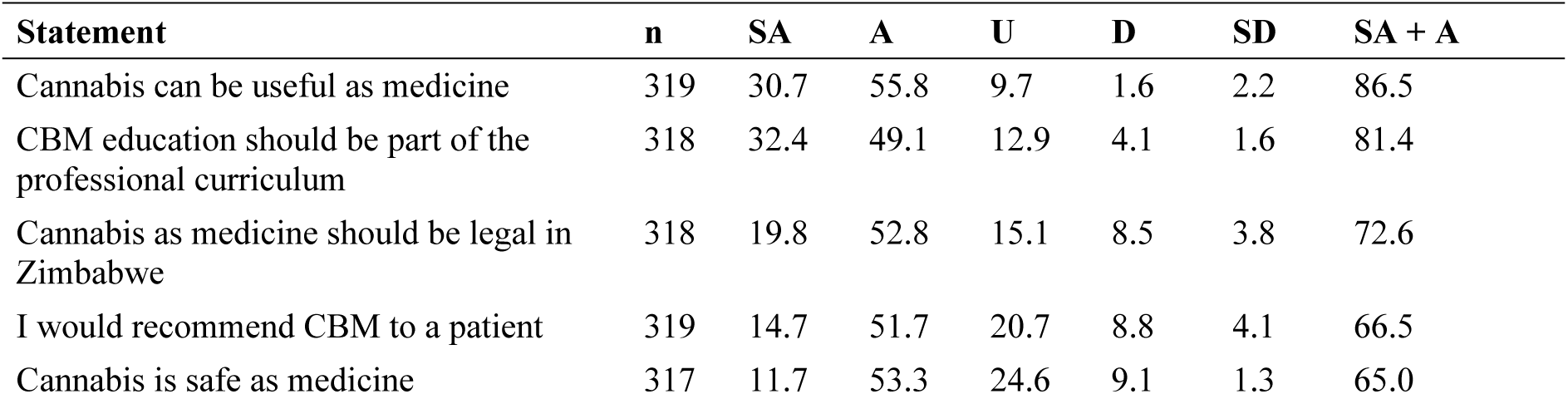
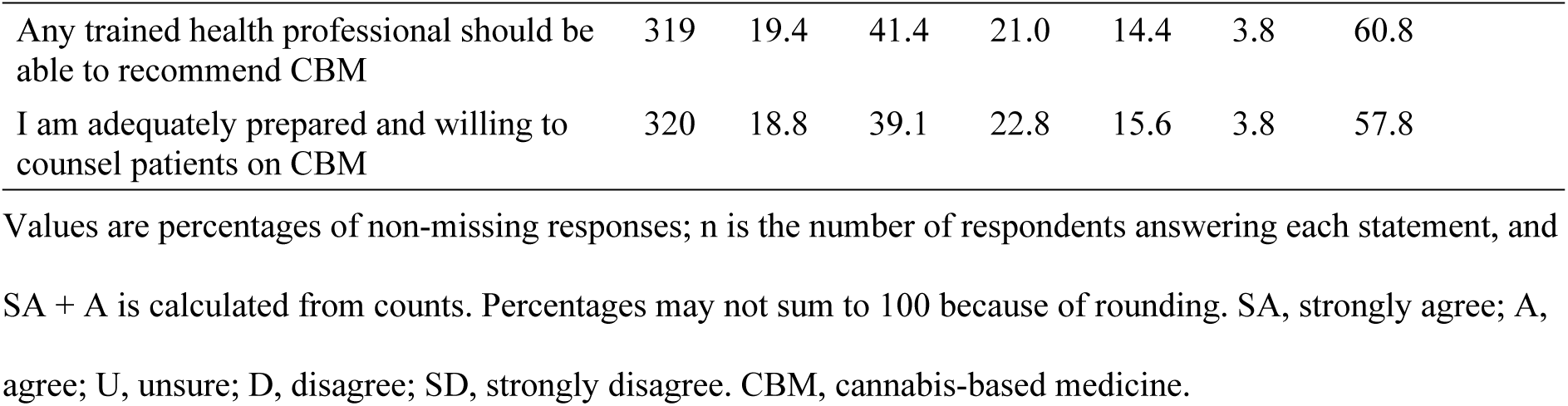
Attitudes towards cannabis-based medicine (%)

### Differences between groups

Knowledge scores differed across professions (Kruskal–Wallis H = 20.19, df = 4, p < 0.001), with medians of 6 among pharmacists, 5 among students, 4 among physicians and nurses, and 2 among wellness therapists (Table 4). Pharmacists were the most likely to have handled CBM in practice (40.3%) and to have patients using cannabis products (37.1%). Preparedness to counsel differed between groups (p = 0.031), ranging from 65.0% among pharmacists to 40.0% among physicians, as did willingness to recommend CBM (p = 0.043). Support for curriculum inclusion also differed (p < 0.001): 89.3% of pharmacists and 89.5% of students agreed, compared with 66.1% of physicians and 52.9% of wellness therapists. Previous training did not differ significantly between groups and was low in all of them (5.9–21.0%). In exploratory unadjusted comparisons, knowledge scores did not differ by gender (p = 0.59), location (p = 0.95), or highest qualification (p = 0.24). Women were less likely than men to feel prepared to counsel (51.8%, 86/166, vs 64.4%, 96/149; p = 0.024) or to recommend CBM (59.0%, 98/166, vs 74.3%, 110/148; p = 0.004). Students had similar knowledge to practitioners (median 5, IQR 4–7, vs 5, IQR 3–6; p = 0.090) but were more likely to consider CBM useful (94.7%, 71/75, vs 83.9%, 203/242; p = 0.017) and to support curriculum inclusion (89.5%, 68/76, vs 78.8%, 189/240; p = 0.037), and fewer had handled CBM in practice (6.5%, 5/77, vs 27.5%, 67/244; p < 0.001); only 12.8% (10/78) had received any CBM training. Respondents with a postgraduate qualification were less likely to feel prepared (41.5%, 22/53) than those with a bachelor’s degree (60.8%, 107/176) or a certificate or diploma (60.2%, 53/88; p = 0.037).

**Table 4.** Knowledge, experience and attitudes by professional group.

| **Measure** | **Pharmacists** | **Students** | **Physicians** | **Nurses** | **Wellness therapists** | **p** |
|---|---|---|---|---|---|---|
| Knowledge score /8, median (IQR); n | 6 (4–7); 120 | 5 (4–7); 77 | 4 (1.75–6); 56 | 4 (2–5); 45 | 2 (0–6); 17 | <0.001<sup>a</sup> |
| Previous CBM training | 26/124 (21.0) | 10/78 (12.8) | 7/56 (12.5) | 6/47 (12.8) | 1/17 (5.9) | 0.357<sup>b</sup> |
| Ever prescribed, dispensed, recommended or administered CBM | 50/124 (40.3) | 5/77 (6.5) | 12/56 (21.4) | 3/47 (6.4) | 2/17 (11.8) | <0.001<sup>b</sup> |
| Has patients using cannabis products | 46/124 (37.1) | 2/75 (2.7) | 15/56 (26.8) | 9/47 (19.1) | 3/17 (17.6) | <0.001<sup>b</sup> |
| Would recommend CBM | 94/123 (76.4) | 47/75 (62.7) | 35/56 (62.5) | 25/46 (54.3) | 10/17 (58.8) | 0.043 |
| Prepared and willing to counsel | 80/123 (65.0) | 48/77 (62.3) | 22/55 (40.0) | 26/46 (56.5) | 9/17 (52.9) | 0.031 |
| Supports curriculum inclusion | 109/122 (89.3) | 68/76 (89.5) | 37/56 (66.1) | 34/45 (75.6) | 9/17 (52.9) | <0.001<sup>b</sup> |
| Any trained professional may recommend CBM | 83/123 (67.5) | 44/77 (57.1) | 29/55 (52.7) | 30/45 (66.7) | 8/17 (47.1) | 0.182 |

Values are n/N (%) unless stated; attitude rows combine agree and strongly agree. <sup>a</sup>Kruskal–Wallis test. Other rows: chi-square test; <sup>b</sup>Fisher's exact test because at least one expected cell count was below five. Three respondents with missing profession are excluded. p values are unadjusted and refer to all five groups. CBM, cannabis-based medicine; IQR, interquartile range.

### Factors associated with preparedness to counsel

Complete data for the regression model were available for 289 participants, of whom 170 felt prepared to counsel (Table 5). Each additional correct knowledge answer was associated with higher odds of reported preparedness (adjusted OR 1.37, 95% CI 1.21–1.54, p < 0.001).

**Table 5.** Factors associated with feeling prepared and willing to counsel patients.

| **Variable** | **Adjusted OR (95% CI)** | **p** |
|---|---|---|
| Knowledge score, per correct answer | 1.37 (1.21–1.54) | <0.001 |
| *Profession (reference: pharmacist)* |  |  |
| Health professions student | 0.95 (0.46–1.96) | 0.898 |
| Physician | 0.68 (0.29–1.58) | 0.369 |
| Nurse | 1.59 (0.66–3.84) | 0.302 |
| Wellness therapist | 1.78 (0.47–6.82) | 0.399 |
| Previous CBM training | 2.05 (0.90–4.68) | 0.087 |
| Ever prescribed, dispensed, recommended or administered CBM | 1.47 (0.70–3.06) | 0.308 |
| Age, per year | 0.98 (0.95–1.01) | 0.116 |
| Female gender (reference: male) | 0.48 (0.28–0.83) | 0.009 |

Multivariable logistic regression; n = 289 with complete data, 170 of whom agreed or strongly agreed that they were prepared and willing to counsel. CBM, cannabis-based medicine; CI, confidence interval; OR, odds ratio.

Women reported lower preparedness than men after adjustment (adjusted OR 0.48, 95% CI 0.28–0.83, p = 0.009). Previous CBM training showed a positive but statistically uncertain association (adjusted OR 2.05, 95% CI 0.90–4.68). In the unadjusted model, physicians had lower odds of feeling prepared than pharmacists (OR 0.40, 95% CI 0.20–0.79), but after adjustment for knowledge, previous CBM training and experience, age and gender, profession was no longer significantly associated with preparedness (physicians: adjusted OR 0.68, 95% CI 0.29–1.58). When all five response levels of preparedness were analysed, the pattern was unchanged: each additional correct knowledge answer was associated with greater preparedness (OR 1.28, p < 0.001), women reported feeling less prepared than men (OR 0.60, p = 0.023), and profession was not significantly associated with preparedness.

### Perceived barriers

Concern about the abuse potential of cannabis was the most frequently endorsed barrier (92.7%, 292/315), followed by inadequate research and lack of clinical guidelines (89.6%, 284/317). More than four in five respondents also cited social stigma (84.5%, 267/316), a lack of standardised and quality-assured CBM products (83.6%, 266/318) and concern about adverse effects (81.6%, 258/316). Cost was the least endorsed barrier (52.2%, 166/318).

### Perceived medical uses

Agreement that CBM is useful was highest for chronic pain (78.4%), anxiety, depression and post-traumatic stress disorder (72.4%), and sleep disorders (69.1%) (Table 6). By contrast, more than half of respondents were unsure whether CBM is useful for neurodegenerative diseases (55.1%), childhood seizure disorders (54.4%) and spasticity in multiple sclerosis (53.2%), the last two of which are indications for authorised cannabinoid medicines.

**Table 6.**
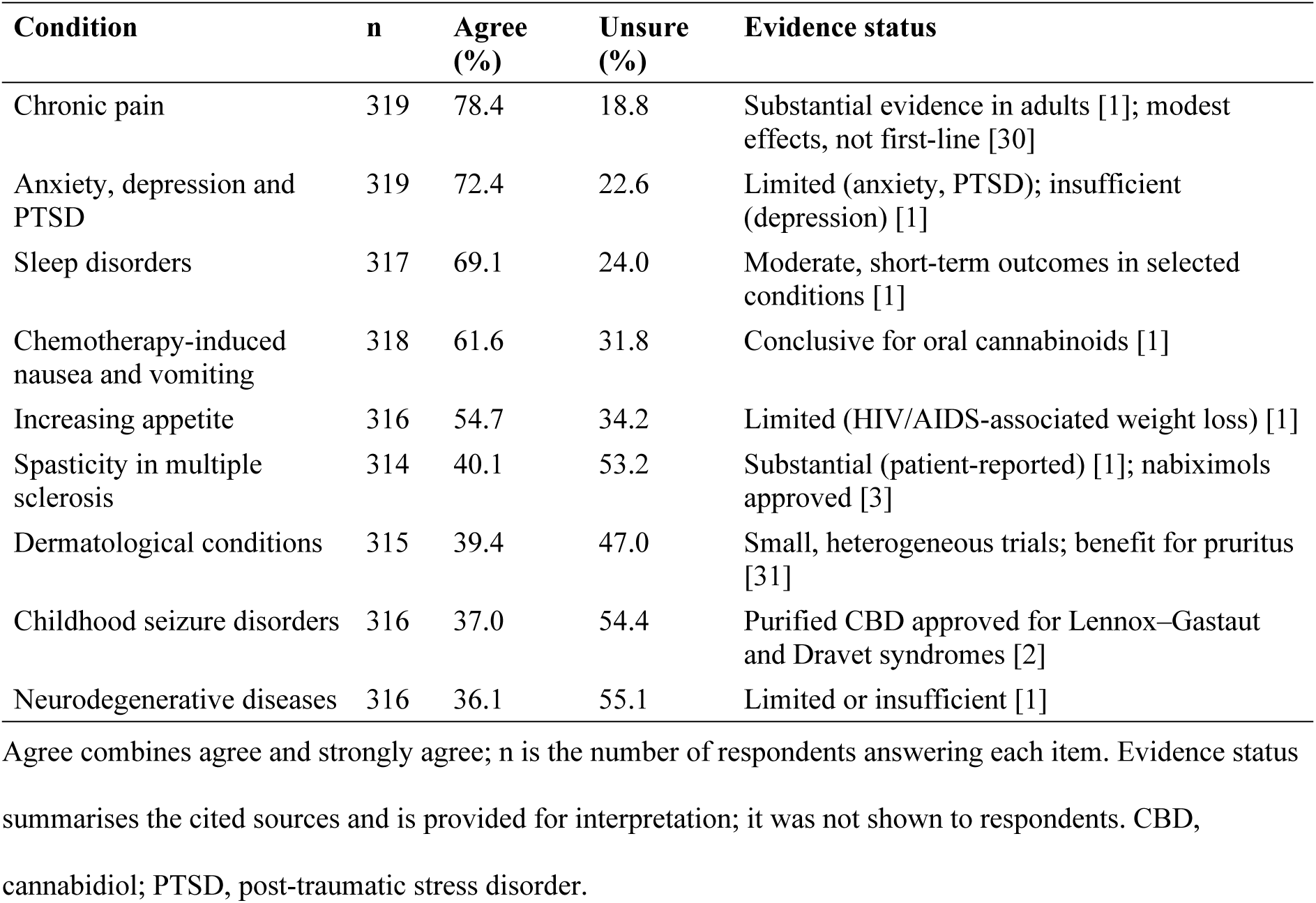
Perceived medical uses compared with the strength of current evidence.

### Information sources and educational needs

Respondents most often obtained information on CBM from the internet, YouTube or social media (73.7%) and colleagues (68.2%), whereas formal sources such as conferences (39.4%) and journals (38.2%) were used by fewer than half (Table 7). For future learning, respondents preferred continuing professional education (94.0%, 95% CI 90.8–96.1), followed by conferences (88.6%), webinars (83.3%) and journals (80.5%). Almost two-thirds (61.4%, 196/319) left contact details to be informed about future educational opportunities. Oral gummies or capsules were the most preferred dosage form (81.2%, 255/314), followed by sublingual drops (74.7%, 230/308), transdermal patches (70.9%, 217/306), inhalation (58.1%, 180/310) and rectal suppositories (53.2%, 164/308). A monthly cost below US$25 per patient was considered acceptable by 77.7% (247/318).

**Table 7.**
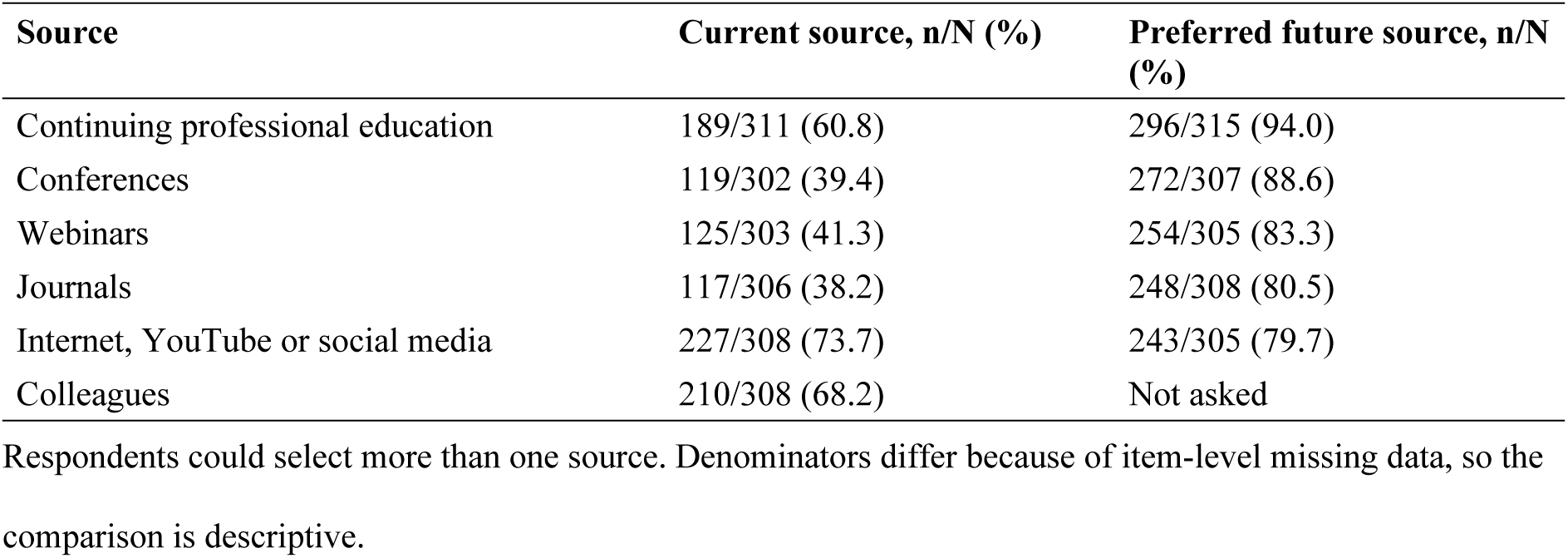
Current and preferred sources of information on cannabis-based medicine.

## Discussion

To our knowledge, this is the first study to examine healthcare professionals’ and health professions students’ knowledge, attitudes and educational needs regarding CBM in Zimbabwe. Although most respondents recognised its potential medical value, fewer than six in ten felt adequately prepared and willing to counsel patients, and only 15.4% reported previous training. Responses to the knowledge statements showed substantial uncertainty about safety and therapeutic indications. Higher knowledge scores were associated with greater self-reported preparedness, while professional-group differences were no longer statistically significant after adjustment. These findings identify areas for strengthening pre-registration education and continuing professional development.

### Support exceeds preparedness

The gap between favourable attitudes and low preparedness mirrors international findings [8, 9, 11, 12] and extends them to a southern African setting with a different regulatory history and training system. In Zimbabwe, the gap matters because the regulatory framework is already in place [4, 5] and patients are already using cannabis [7]. Limited professional preparedness may leave patients without adequate guidance on cannabinoid use, potentially increasing reliance on informal information sources. The findings can be considered in relation to the Theory of Planned Behaviour, which recognises that favourable attitudes alone may not translate into intended behaviour or clinical practice [32]. Although the theory was not formally tested here, the gap between support for CBM and self-reported preparedness highlights the need to address factors beyond attitudes in professional education.

### Uncertainty rather than misconception

For seven of the eight knowledge statements, uncertainty was more common than an incorrect response, suggesting that many respondents were unable to answer confidently rather than holding clearly incorrect beliefs. Few believed that CBM is safe in pregnancy or free of drug interactions, but more than a quarter could not say. This pattern supports the view that some professional hesitation reflects limited familiarity with the evidence rather than firmly held misconceptions [8, 10]. It points to specific topics for education, particularly drug interactions and safety in pregnancy, although the effect of teaching cannot be inferred from this survey. CBD inhibits several cytochrome P450 enzymes and has clinically relevant interactions and adverse effects at therapeutic doses [33], and THC-containing products carry risks in pregnancy, for mental health and of dependence [34].

The CBD abuse-potential item was the only one on which incorrect answers outnumbered uncertain ones, and it had the weakest item–rest correlation (0.36). The World Health Organization has concluded that CBD does not show abuse or dependence potential [29], yet a third of respondents disagreed. Concern about the abuse potential of cannabis was also the most frequently endorsed barrier; that item referred to cannabis generally, for which dependence and harmful use are recognised concerns, but together the two findings are consistent with CBD being conflated with cannabis or with THC. The distinction is of practical importance in Zimbabwe, where MCAZ registers hemp-derived CBD products as complementary medicines [5], whereas THC-containing products fall under a separate regulatory category. Respondents may also have read “no abuse potential” as an absolute claim or had THC-contaminated products in mind, so this item should be interpreted cautiously and refined in future versions of the questionnaire.

### Perceived uses and the evidence

Respondents were more likely to recognise commonly discussed uses of cannabis than some indications supported by clinical trials and authorised cannabinoid medicines. Agreement was highest for chronic pain, anxiety and sleep, conditions widely associated with consumer CBD use, but the evidence for anxiety, depression and post-traumatic stress disorder is limited or insufficient [1]. Conversely, most respondents were unsure about childhood seizure disorders and multiple sclerosis spasticity, two indications supported by authorised products and strong trial evidence [1–3]. Because evidence is specific to the cannabinoid, product, dose and indication, education should teach professionals to appraise evidence accordingly.

### Differences between professions

Pharmacists had the highest knowledge scores, the most practical experience and the greatest readiness to counsel. Pharmacists are often the first point of contact for patients seeking CBD products, and international reviews describe pharmacists who accept a role in cannabinoid care but feel underprepared for it [15, 16]. Physicians reported lower knowledge and the lowest preparedness to counsel, a pattern also seen among Ghanaian clinicians, for whom stigma and legal uncertainty shaped prescribing intentions [23]. Although physicians reported lower preparedness than pharmacists, this difference was no longer statistically significant after adjustment for knowledge, previous training, experience and demographic characteristics. The findings are compatible with education playing a role, although the observational design cannot establish the reasons for differences between professions; physicians may benefit from the same evidence-focused content, delivered through medical CME channels. Even so, two-thirds of physicians supported curriculum inclusion.

Students’ knowledge was similar to that of practising professionals and close to that of pharmacists, yet only 12.8% had received any CBM training, and few had handled CBM in practice. They were more likely than practitioners to regard CBM as useful and to support curriculum inclusion (89.5%), suggesting both a gap in current pre-registration teaching and a receptive audience for addressing it before graduates enter practice. Reviews of medical cannabis education among trainees report that formal teaching is uncommon and that perceived familiarity does not translate into confidence [17, 18]. Wellness therapists had the lowest knowledge scores, but the group was small (n = 17), and its estimates are imprecise.

The gender association was exploratory and concerns self-assessed preparedness rather than observed counselling performance; it should be examined in future studies before explanations are proposed.

### Implications for education

The contrast between current and preferred information sources strengthens the educational interpretation. Respondents relied mostly on the internet and colleagues, sources of variable reliability, yet almost all wanted structured continuing education, which suggests that informal sources are filling a gap left by limited formal provision. In pre-registration programmes for pharmacy, medicine and nursing, core content on the endocannabinoid system, cannabinoid pharmacology, evidence-based indications, adverse effects and interactions, and the Zimbabwean legal framework could be integrated into existing pharmacology and therapeutics teaching. For practising healthcare professionals, accredited continuing professional development (CPD) programmes could be offered through conferences, webinars and continuing medical education (CME) events, in line with respondents’ preferred learning formats. Case-based learning could address common clinical scenarios, including potential drug interactions in patients using cannabinoids, and safety considerations during pregnancy. These priorities map closely onto the six core competencies recently proposed by an international expert panel [22]: the endocannabinoid system (uncertainty about cannabinoid receptors), the constituents of the plant (confusion between CBD and THC), the evidence base (uncertainty about authorised indications), the risks of use (drug interactions and pregnancy), basic clinical management (low preparedness to counsel) and the legal and regulatory landscape (the national framework). This framework could therefore be adapted to the Zimbabwean regulatory context. Interprofessional learning could help clarify the respective roles of prescribers and pharmacists in cannabinoid-related care.

Future educational interventions should be evaluated before and after training, using measures of knowledge, clinical decision-making and counselling competence. The present knowledge items would first need refinement for this purpose.

### Strengths and limitations

Strengths of this study include a relatively large sample across five professional groups, factual knowledge statements rather than self-rated knowledge alone, the inclusion of students, screening for duplicate submissions, and an adjusted analysis of preparedness. Convenience sampling, the over-representation of pharmacists and of Harare, and recruitment through CME events and conferences mean that the findings may not represent all healthcare professionals in Zimbabwe; respondents interested in CBM may have been more likely to participate. The final analytic sample represented 77.3% of the prespecified target; a participation rate could not be calculated because the sampling frame was unknown. Duplicate screening relied on the exported data; repeat submissions without a shared identifier may have been missed.

The knowledge instrument was short, developed for this study and not formally validated; although its internal consistency was acceptable (KR-20 = 0.79), the CBD abuse item performed weakly. Treating “unsure” as not correct is conservative and may underestimate partial knowledge. Cronbach’s alpha for the attitude items does not establish them as a single scale. Preparedness was measured with a single self-rated item that combined being prepared with being willing to counsel, so respondents who felt prepared but unwilling, or the reverse, cannot be distinguished, and the item reflects perceived rather than demonstrated competence. Practice setting was not recorded for students and was missing for some practitioners, and students’ institution, programme and year of study were not collected. The group comparisons were exploratory and unadjusted for multiple testing, and the regression model was limited to complete cases and to covariates chosen a priori. The prize draw may have affected who took part, and the cross-sectional design captures views at one point during a period of regulatory change and cannot establish causation. Future studies should assess whether self-reported preparedness reflects demonstrated counselling competence.

## Conclusions

Health professionals and students in Zimbabwe generally expressed favourable attitudes towards cannabis-based medicine, although fewer reported feeling adequately prepared to counsel patients. Their knowledge gaps were largely gaps of uncertainty; preparedness was higher among those with greater knowledge, most relied on informal sources, and almost all wanted structured education. Integrating cannabinoid therapeutics into pre-registration curricula, which most students supported, and into accredited continuing professional development could help bridge the gap between regulatory progress and safe clinical practice. Educational programmes should prioritise evidence-based indications, drug interactions, safety during pregnancy, the distinct pharmacological and therapeutic profiles of different cannabinoids, product quality and the national regulatory framework.

## Data Availability

All relevant data are within the manuscript and its Supporting Information files. The de-identified minimal data set for the 327 analysed participants, with codebook, data management steps and exclusion log, is provided as S1 Dataset. Contact details, prize-draw entries and free-text responses were removed to protect participant confidentiality, and responses from individuals who did not consent are not included.

## Acknowledgements

The authors thank the healthcare professionals and students who took part, and the professional associations, healthcare facilities and conference and CME organisers who helped distribute the survey. We also thank Mr Felix Madya for his critical review of the manuscript.

## Supporting information

**S1 Checklist.** STROBE and CHERRIES reporting checklists.

**S1 File.** Healthcare professional and student questionnaire and informed consent form.

**S1 Dataset.** De-identified dataset of the 327 analysed participants, with codebook, data management steps and exclusion log.

## References

1. National Academies of Sciences, Engineering, and Medicine. The health effects of cannabis and cannabinoids: the current state of evidence and recommendations for research. Washington, DC: National Academies Press; 2017. doi:10.17226/24625

2. Abu-Sawwa R, Stehling C. Epidiolex (cannabidiol) primer: frequently asked questions for patients and caregivers. J Pediatr Pharmacol Ther. 2020;25(1):75–7. doi:10.5863/1551-6776-25.1.75

3. Giacoppo S, Bramanti P, Mazzon E. Sativex in the management of multiple sclerosis-related spasticity: an overview of the last decade of clinical evaluation. Mult Scler Relat Disord. 2017;17:22–31. doi:10.1016/j.msard.2017.06.015

4. Government of Zimbabwe. Dangerous Drugs (Production of Cannabis for Medicinal and Scientific Use) Regulations. Statutory Instrument 62 of 2018. Harare: Government Printer; 2018.

5. Medicines Control Authority of Zimbabwe. Circular 17 of 2022: registration of hemp-based cannabidiol products as complementary medicines. Harare: MCAZ; 2022. https://portal.mcaz.co.zw/sdm_downloads/circular-17-of-2022-cbd-products/. Accessed 15 Oct 2026.

6. Kitchen C, Kabba JA, Fang Y. Status and impacts of recreational and medicinal cannabis policies in Africa: a systematic review and thematic analysis of published and “gray” literature. Cannabis Cannabinoid Res. 2022;7(3):239–61. doi:10.1089/can.2021.0110

7. Manyau MC, Changadzo KP, Mudziti T. Perceptions and prevalence of marijuana use among cancer patients managed at an outpatient department in Zimbabwe: a brief report. J Oncol Pharm Pract. 2026;32(2):297–303. doi:10.1177/10781552221118026

8. Gardiner KM, Singleton JA, Sheridan J, Kyle GJ, Nissen LM. Health professional beliefs, knowledge, and concerns surrounding medicinal cannabis – a systematic review. PLoS One. 2019;14(5):e0216556. doi:10.1371/journal.pone.0216556

9. Weisman JM, Rodríguez M. A systematic review of medical students’ and professionals’ attitudes and knowledge regarding medical cannabis. J Cannabis Res. 2021;3(1):47. doi:10.1186/s42238-021-00100-1

10. Ziemianski D, Capler R, Tekanoff R, Lacasse A, Luconi F, Ware MA. Cannabis in medicine: a national educational needs assessment among Canadian physicians. BMC Med Educ. 2015;15:52. doi:10.1186/s12909-015-0335-0

11. Karanges EA, Suraev A, Elias N, Manocha R, McGregor IS. Knowledge and attitudes of Australian general practitioners towards medicinal cannabis: a cross-sectional survey. BMJ Open. 2018;8(7):e022101. doi:10.1136/bmjopen-2018-022101

12. Philpot LM, Ebbert JO, Hurt RT. A survey of the attitudes, beliefs and knowledge about medical cannabis among primary care providers. BMC Fam Pract. 2019;20(1):17. doi:10.1186/s12875-019-0906-y

13. Zylla D, Steele G, Eklund J, Mettner J, Arneson T. Oncology clinicians and the Minnesota medical cannabis program: a survey on medical cannabis practice patterns, barriers to enrollment, and educational needs. Cannabis Cannabinoid Res. 2018;3(1):195–202. doi:10.1089/can.2018.0029

14. Balneaves LG, Alraja A, Ziemianski D, McCuaig F, Ware M. A national needs assessment of Canadian nurse practitioners regarding cannabis for therapeutic purposes. Cannabis Cannabinoid Res. 2018;3(1):66–73. doi:10.1089/can.2018.0002

15. Hwang J, Arneson T, St Peter W. Minnesota pharmacists and medical cannabis: a survey of knowledge, concerns, and interest prior to program launch. P T. 2016;41(11):716– 22.

16. Sabmeethavorn Q, Bonomo YA, Hallinan CM. Pharmacists’ perceptions and experiences of medicinal cannabis dispensing: a narrative review with a systematic approach. Int J Pharm Pract. 2022;30(3):204–14. doi:10.1093/ijpp/riac005

17. Zolotov Y, Metri S, Calabria E, Kogan M. Medical cannabis education among healthcare trainees: a scoping review. Complement Ther Med. 2021;58:102675. doi:10.1016/j.ctim.2021.102675

18. Jankie S, Sewdass K, Smith W, Naraynsingh C, Johnson J, Farnon N, et al. A cross-sectional survey of prospective healthcare professionals’ knowledge, attitudes and perceptions of medical cannabis. Explor Res Clin Soc Pharm. 2023;10:100275. doi:10.1016/j.rcsop.2023.100275

19. Kruger DJ, Mokbel MA, Clauw DJ, Boehnke KF. Assessing health care providers’ knowledge of medical cannabis. Cannabis Cannabinoid Res. 2022;7(4):501–7. doi:10.1089/can.2021.0032

20. Kumar L, Wang E, Mathai DS, Zamarripa CA, Spindle TR, Vandrey R, et al. Knowledge, attitudes, and concerns about medical cannabis among U.S. healthcare professionals. J Cannabis Res. 2026;8:88. doi:10.1186/s42238-026-00450-8

21. Denneler T, Mahling M, Hermann S, Stengel A, Zipfel S, Herrmann-Werner A, et al. Medical students’ attitudes and perceived competence regarding medical cannabis and its suggestibility. BMC Med Educ. 2024;24(1):149. doi:10.1186/s12909-024-05089-8

22. Zolotov Y, Mendoza Temple L, Isralowitz R, Gorelick DA, Abraham R, Abrams DI, et al. Developing medical cannabis competencies: a consensus statement. JAMA Netw Open. 2025;8(10):e2535049. doi:10.1001/jamanetworkopen.2025.35049

23. Nortey RA, Aidoo A, Amponsah SK. Utilization of medicinal hemp: a qualitative analysis of clinicians’ perspectives in Ghana. J Cannabis Res. 2025;7(1):16. doi:10.1186/s42238-025-00271-1

24. Adebisi YA, Olaoye DQ. Medical use of cannabis in Africa: the pharmacists’ perspective. Innov Pharm. 2022;13(1). doi:10.24926/iip.v13i1.4430

25. von Elm E, Altman DG, Egger M, Pocock SJ, Gøtzsche PC, Vandenbroucke JP. The Strengthening the Reporting of Observational Studies in Epidemiology (STROBE) statement: guidelines for reporting observational studies. Lancet. 2007;370(9596):1453–7. doi:10.1016/S0140-6736(07)61602-X

26. Eysenbach G. Improving the quality of web surveys: the Checklist for Reporting Results of Internet E-Surveys (CHERRIES). J Med Internet Res. 2004;6(3):e34. doi:10.2196/jmir.6.3.e34

27. Harris PA, Taylor R, Thielke R, Payne J, Gonzalez N, Conde JG. Research electronic data capture (REDCap) – a metadata-driven methodology and workflow process for providing translational research informatics support. J Biomed Inform. 2009;42(2):377–81. doi:10.1016/j.jbi.2008.08.010

28. Harris PA, Taylor R, Minor BL, Elliott V, Fernandez M, O’Neal L, et al. The REDCap consortium: building an international community of software platform partners. J Biomed Inform. 2019;95:103208. doi:10.1016/j.jbi.2019.103208

29. World Health Organization. Cannabidiol (CBD): critical review report. Expert Committee on Drug Dependence, fortieth meeting. Geneva: WHO; 2018.

30. Häuser W, Finn DP, Kalso E, Krcevski-Skvarc N, Kress HG, Morlion B, et al. European Pain Federation (EFIC) position paper on appropriate use of cannabis-based medicines and medical cannabis for chronic pain management. Eur J Pain. 2018;22(9):1547–64. doi:10.1002/ejp.1297

31. Sermsaksasithorn P, Nopsopon T, Samuthpongtorn C, Chotirosniramit K, Pongpirul K. Cannabis and cannabinoids in dermatology: a systematic review and meta-analysis of quantitative outcomes. Front Pharmacol. 2025;16:1609667. doi:10.3389/fphar.2025.1609667

32. Ajzen I. The theory of planned behavior. Organ Behav Hum Decis Process. 1991;50(2):179–211. doi:10.1016/0749-5978(91)90020-T

33. Chesney E, Oliver D, Green A, Sovi S, Wilson J, Englund A, et al. Adverse effects of cannabidiol: a systematic review and meta-analysis of randomized clinical trials. Neuropsychopharmacology. 2020;45(11):1799–806. doi:10.1038/s41386-020-0667-2

34. Gorelick DA. Cannabis-related disorders and toxic effects. N Engl J Med. 2023;389(24):2267–75. doi:10.1056/NEJMra2212152

